# Prevalence and Clinical-Epidemiological Profile of Germinal Matrix Hemorrhage in Preterm Newborns at a Reference Neonatal Intensive Care Unit in Northern Brazil

**DOI:** 10.64898/2026.11.30.26369267

**Authors:** Thiago Mourao Lopes Petillo, Luiza Helena Mendes Lobato, Marcus Rogerio Lola de Andrade

## Abstract

**Background:** Germinal matrix hemorrhage (GMH) is one of the most frequent intracranial injuries in preterm neonates and a leading cause of neonatal morbidity, mortality, and long-term neurodevelopmental impairment.

**Objective:** To determine the prevalence and characterize the clinical, perinatal, and ultrasonographic profile of GMH among preterm newborns admitted to the Neonatal Intensive Care Unit (NICU) of Fundacao Santa Casa de Misericordia do Para (FSCMPA), Northern Brazil, and to compare clinical variables between mild/moderate and severe hemorrhage grades.

**Methods:** This retrospective, analytical, cross-sectional study evaluated medical records and bedside transfontanellar ultrasonography (TFUS) reports of preterm newborns admitted to the NICU between February and June 2019. GMH was graded according to Papile’s classification (Grades I-IV). Clinical and perinatal characteristics—including gestational age, birth weight, delivery mode, 1- and 5-minute Apgar scores, antenatal corticosteroid exposure, and exogenous surfactant therapy—were analyzed across severity groups.

**Results:** Among 123 newborns screened by TFUS, 72 (58.6%) had confirmed GMH. Sex distribution (50.0% female; 50.0% male) and delivery mode (50.0% vaginal; 50.0% cesarean section) were evenly balanced. Mean gestational age was 30.6 +/−3.1 weeks (median: 32.0; range: 24-35 weeks), and mean birth weight was 1,177.1 +/−369.7 g (median: 1,169.5; range: 535-1,960 g), with 80.6% weighing <1,500 g. Antenatal corticosteroids were administered in only 26.4% (n = 19) of cases, whereas exogenous surfactant was required in 59.7% (n = 43). According to Papile’s system, Grade I accounted for 63.9% (n = 46), Grade II for 19.4% (n = 14), Grade III for 11.1% (n = 8), and Grade IV for 5.6% (n = 4). Infants with severe GMH (Grades III-IV; n = 12) had significantly lower 1-minute Apgar scores than those with mild/moderate GMH (Grades I-II; n = 60) (median 4.0 vs. 7.0; p = 0.036).

**Conclusion:** GMH exhibited high prevalence (58.6%) among screened preterm neonates, predominantly affecting very-low-birth-weight infants with low antenatal corticosteroid coverage. Lower 1-minute Apgar scores were significantly associated with severe intraventricular hemorrhage (Grades III-IV), underscoring the importance of perinatal stabilization and routine bedside TFUS screening.

## 1. Introduction

Germinal matrix hemorrhage (GMH) is one of the most common neurological injuries encountered during the neonatal period (1, 2). It poses a substantial clinical challenge in preterm infants due to its high incidence, risk of acute hemodynamic deterioration, and long-term neurodevelopmental sequelae, standing as a major determinant of neonatal morbidity and mortality (3, 4).

Epidemiological studies indicate that approximately 20% to 25% of low-birth-weight preterm infants develop some degree of GMH, and 10% to 15% of neonates weighing less than 1,500 g experience severe hemorrhage (5). Among survivors of severe lesions, more than three-quarters exhibit long-term cognitive impairment, post-hemorrhagic hydrocephalus, or cerebral palsy (1, 5).

Pathophysiologically, GMH arises in premature neonates due to the persistence of an immature, richly vascularized subependymal germinal matrix adjacent to the lateral ventricles (6). Its fragile capillary network lacks mature pericyte and astrocyte support, rendering it highly vulnerable to fluctuations in cerebral blood flow triggered by perinatal asphyxia, respiratory distress, positive-pressure ventilation, and systemic hypotension (5–8). Antenatal corticosteroid administration is a well-established protective intervention that promotes microvascular maturation and reduces GMH incidence, whereas postnatal respiratory distress requiring surfactant therapy reflects pulmonary immaturity closely linked to intracranial bleeding (5, 7).

Bedside transfontanellar ultrasonography (TFUS) remains the gold standard for initial screening and serial monitoring in the Neonatal Intensive Care Unit (NICU) owing to its portability, safety, and high diagnostic accuracy (9–11). Using the classic grading system established by Papile et al. (12)—Grade I (subependymal hemorrhage confined to the germinal matrix), Grade II (intraventricular hemorrhage without ventricular dilatation), Grade III (intraventricular hemorrhage with ventricular dilatation), and Grade IV (intraventricular hemorrhage with parenchymal hemorrhagic infarction)—this study aimed to determine the prevalence and clinical-perinatal profile of GMH at a tertiary maternal-child referral center in Northern Brazil, comparing characteristics between mild/moderate and severe hemorrhage grades.

## 2. Methods

### 2.1 Study Design and Setting

This retrospective, analytical, cross-sectional study was conducted at the Department of Diagnostic Imaging and the NICU of Fundacao Santa Casa de Misericordia do Para (FSCMPA), a public tertiary referral center for high-risk obstetrics and neonatal intensive care in Belem, Para, Brazil.

### 2.2 Ethical Considerations

The study adhered to the Declaration of Helsinki and Brazilian National Health Council Resolution No. 466/12. The protocol was approved by the Research Ethics Committee (Comite de Etica em Pesquisa) of Fundacao Santa Casa de Misericordia do Para (CAAE: 20702919.2.0000.5171). Individual informed consent was waived because the study relied exclusively on anonymized secondary electronic medical records.

### 2.3 Study Population and Eligibility Criteria

All preterm newborns admitted to the NICU of FSCMPA between February and June 2019 who underwent bedside TFUS screening were evaluated. Newborns with sonographically confirmed GMH were included in the clinical-epidemiological analysis. Infants with normal cranial ultrasound findings, alternative central nervous system pathologies, or incomplete medical charts were excluded from the case series.

### 2.4 Data Collection and Statistical Analysis

Data were extracted from the institutional electronic health record system (MVPEP) using a standardized instrument capturing sex, gestational age (in completed weeks), birth weight (in grams), mode of delivery (vaginal vs. cesarean section), 1- and 5-minute Apgar scores, maternal antenatal corticosteroid exposure, postnatal exogenous surfactant administration, and TFUS severity graded according to Papile’s criteria (12).

Statistical analyses were performed using BioEstat 5.0 and standard statistical routines. Continuous variables were summarized as means +/−standard deviations (SD), medians, interquartile ranges (IQR), and full ranges; categorical variables were expressed as absolute counts and percentages. Comparative analyses between mild/moderate GMH (Grades I-II) and severe GMH (Grades III-IV) were conducted using Welch’s two-sample *t*-test, the Mann-Whitney *U* test, and Fisher’s exact test, with two-tailed *p* < 0.05 considered statistically significant.

## 3. Results

During the 5-month study period, 123 preterm newborns underwent bedside TFUS in the NICU, of whom 72 (58.6%) had confirmed GMH and 51 (41.4%) exhibited normal sonographic examinations.

Among the 72 infants diagnosed with GMH, sex distribution was evenly balanced (36 females [50.0%] and 36 males [50.0%]), as was delivery mode (36 vaginal deliveries [50.0%] and 36 cesarean sections [50.0%]) (Table 1). Gestational age ranged from 24 to 35 weeks, with a mean of 30.6 +/−3.1 weeks (median: 32.0; IQR: 28.0-33.0; mode: 32 weeks); nearly half (48.6%; n = 35) were born at <32 weeks of gestation. Birth weight ranged from 535 g to 1,960 g, with a mean of 1,177.1 +/−369.7 g (median: 1,169.5 g; IQR: 892.5-1,422.5 g; mode: 1,376 g). Overall, 80.6% (n = 58) were very-low-birth-weight infants (<1,500 g), including 37.5% (n = 27) with extremely low birth weight (<1,000 g).

**Table 1.** Baseline clinical, perinatal, and therapeutic characteristics of preterm newborns with germinal matrix hemorrhage (n = 72).

| **Characteristic** | **Category / Metric** | **Value** |
|---|---|---|
| **Sex** | Female / Male, n (%) | 36 (50.0%) / 36 (50.0%) |
| **Mode of Delivery** | Vaginal / Cesarean section, n (%) | 36 (50.0%) / 36 (50.0%) |
| **Gestational Age (weeks)** | Mean +/- SD; Median (IQR) [Range] | 30.6 +/- 3.1; 32.0 (28.0-33.0) [24-35] |
|  | <28 weeks (Extremely preterm), n (%) | 10 (13.9%) |
|  | 28-31 weeks (Very preterm), n (%) | 25 (34.7%) |
| 32-35 weeks (Moderate/late preterm), n (%) | 37 (51.4%) |  |
| **Birth Weight (g)** | Mean +/- SD; Median (IQR) [Range] | 1,177.1 +/- 369.7; 1,169.5 (892.5-1,422.5) [535-1,960] |
|  | <1,000 g (Extremely low birth weight), n (%) | 27 (37.5%) |
|  | 1,000-1,499 g (Very low birth weight), n (%) | 31 (43.1%) |
|  | 1,500-1,960 g (Low birth weight), n (%) | 14 (19.4%) |
| **1-Minute Apgar Score (n = 70)** | Mean +/- SD; Median (IQR) [Range] | 5.96 +/- 2.26; 6.0 (4.0-8.0) [1-9] |
|  | Score <7, n (%) | 36 (51.4%) |
| **5-Minute Apgar Score (n = 70)** | Mean +/- SD; Median (IQR) [Range] | 8.33 +/- 0.81; 8.0 (8.0-9.0) [5-9] |
|  | Score <7, n (%) | 2 (2.9%) |
| **Antenatal Corticosteroid** | Administered / Not administered, n (%) | 19 (26.4%) / 53 (73.6%) |
| **Exogenous Surfactant** | Administered / Not administered, n (%) | 43 (59.7%) / 29 (40.3%) |

Note: Apgar scores were documented in 70 of 72 medical records (2 infants were outborn/transferred without delivery room Apgar documentation). SD: standard deviation; IQR: interquartile range.

According to Papile’s sonographic classification, mild hemorrhage (Grade I) was the predominant presentation (63.9%; n = 46), followed by Grade II (19.4%; n = 14), Grade III (11.1%; n = 8), and Grade IV (5.6%; n = 4) (Table 2). Combined, severe intraventricular hemorrhage (Grades III and IV) accounted for 16.7% (n = 12) of all GMH cases.

**Table 2.** Distribution of germinal matrix hemorrhage grades according to Papile’s classification with stratified birth weight and gestational age (n = 72).

| **Papile Grade** | **Cases, n (%)** | **Birth Weight (g), Mean +/- SD** | **Birth Weight (g), Median (IQR)** | **Gestational Age (wk), Mean +/- SD** |
|---|---|---|---|---|
| **Grade I** | 46 (63.9%) | 1,254.6 +/- 378.8 | 1,277.5 (943.8-1,497.5) | 31.1 +/- 3.0 |
| **Grade II** | 14 (19.4%) | 933.4 +/- 261.2 | 890.0 (757.5-1,115.0) | 29.2 +/- 3.0 |
| **Grade III** | 8 (11.1%) | 1,093.3 +/- 298.4 | 1,045.0 (862.5-1,260.0) | 30.1 +/- 3.0 |
| **Grade IV** | 4 (5.6%) | 1,306.3 +/- 402.1 | 1,287.5 (1,071.3-1,522.5) | 31.3 +/- 3.3 |
| **Total** | **72 (100.0%)** | **1,177.1 +/- 369.7** | **1,169.5 (892.5-1,422.5)** | **30.6 +/- 3.1** |

When comparing newborns with mild/moderate GMH (Grades I-II; n = 60) against those with severe GMH (Grades III-IV; n = 12), infants developing severe hemorrhage presented significantly lower 1-minute Apgar scores (mean 4.83 +/−1.95 vs. 6.19 +/−2.27, *p* = 0.047; median 4.0 [IQR: 3.0-6.2] vs. 7.0 [IQR: 5.0-8.0], *p* = 0.036) (Table 3). Furthermore, severe GMH cases showed higher proportions of vaginal delivery (66.7% vs. 46.7%; *p* = 0.343) and exogenous surfactant administration (83.3% vs. 55.0%; *p* = 0.106), although these differences did not reach statistical significance given the limited sample size of the severe subgroup.

**Table 3.** Comparative clinical and perinatal analysis between mild/moderate (Grades I-II) and severe (Grades III-IV) germinal matrix hemorrhage (n = 72).

| **Variable** | **Grades I-II (n = 60)** | **Grades III-IV (n = 12)** | **p-value** |
|---|---|---|---|
| Gestational age (weeks), mean +/- SD | 30.63 +/- 3.09 | 30.50 +/- 3.00 | 0.891<sup>a</sup> |
| Birth weight (g), mean +/- SD | 1,179.6 +/- 378.9 | 1,164.3 +/- 334.1 | 0.889<sup>a</sup> |
| Birth weight <1,500 g, n (%) | 48 (80.0%) | 10 (83.3%) | 1.000<sup>c</sup> |
| Male sex, n (%) | 29 (48.3%) | 7 (58.3%) | 0.753<sup>c</sup> |
| Vaginal delivery, n (%) | 28 (46.7%) | 8 (66.7%) | 0.343<sup>c</sup> |
| 1-minute Apgar score, mean +/- SD<sup>*</sup> | 6.19 +/- 2.27 | 4.83 +/- 1.95 | **0.047<sup>a</sup>** |
| 1-minute Apgar score, median (IQR)<sup>*</sup> | 7.0 (5.0-8.0) | 4.0 (3.0-6.2) | **0.036<sup>b</sup>** |
| 5-minute Apgar score, mean +/- SD<sup>*</sup> | 8.36 +/- 0.83 | 8.17 +/- 0.72 | 0.415<sup>a</sup> |
| Antenatal corticosteroid exposure, n (%) | 15 (25.0%) | 4 (33.3%) | 0.721<sup>c</sup> |
| Exogenous surfactant therapy, n (%) | 33 (55.0%) | 10 (83.3%) | 0.106<sup>c</sup> |

<sup>\*</sup>Available for n = 58 in Grades I-II and n = 12 in Grades III-IV. <sup>a</sup>Welch's two-sample *t*-test; <sup>b</sup>Mann-Whitney *U* test; <sup>c</sup>Fisher's exact test. Bold values indicate statistical significance (*p* < 0.05).

## 4. Discussion

In this cohort of screened preterm neonates at a major public maternal-child referral hospital in Northern Brazil, GMH prevalence reached 58.6%, reflecting the high concentration of extreme prematurity and high-risk pregnancies managed at the institution. Consistent with international and national literature (5, 6), over four-fifths (80.6%) of affected neonates weighed less than 1,500 g at birth, with an overall mean birth weight of 1,177.1 g and mean gestational age of 30.6 weeks.

The severity distribution observed—predominantly Grade I (63.9%) and Grade II (19.4%), with severe hemorrhages (Grades III and IV) representing 16.7% combined—aligns closely with comparable Brazilian neonatal cohorts. Mancini et al. (13), evaluating very-low-birth-weight infants using cranial ultrasonography, similarly reported a predominance of mild subependymal lesions alongside approximately 10% to 15% severe parenchymal involvement. Furthermore, infants with Grade II (mean 933.4 g) and Grade III (mean 1,093.3 g) hemorrhages exhibited lower mean birth weights than those with Grade I lesions (1,254.6 g), reinforcing the inverse relationship between fetal maturity and germinal matrix vascular fragility (5, 7).

A clinically notable finding of our extended perinatal analysis is the statistically significant association between lower 1-minute Apgar scores and severe GMH (median 4.0 in Grades III-IV vs. 7.0 in Grades I-II; *p* = 0.036). Acute perinatal depression and hypoxia-ischemia impair cerebral autoregulation in premature infants, producing pressure-passive cerebral perfusion that predisposes the fragile germinal matrix capillary bed to extensive rupture and ventricular extension (4, 7, 8). Additionally, exogenous surfactant was required in 83.3% of severe GMH cases compared to 55.0% of mild/moderate cases, reflecting the clinical severity of neonatal respiratory distress syndrome and positive-pressure mechanical ventilation in this subgroup (4, 7).

Equally important from a public health standpoint is the remarkably low rate of antenatal corticosteroid exposure in our cohort (26.4%), likely driven by late maternal presentation in advanced preterm labor or emergency referrals from interior municipalities across the Amazon basin. Expanding timely antenatal corticosteroid protocols represents a critical, modifiable target to reduce GMH burden in regional referral centers (5). Limitations of this study include its retrospective single-center design, lack of longitudinal neurodevelopmental follow-up after NICU discharge, and potential survival bias among critically ill extremely preterm neonates who may have expired prior to bedside TFUS screening.

## 5. Conclusion

Germinal matrix hemorrhage affected 58.6% of preterm newborns screened by transfontanellar ultrasonography in this tertiary NICU in Northern Brazil, occurring predominantly in very-low-birth-weight neonates and manifesting primarily as Grade I subependymal hemorrhage. Lower 1-minute Apgar scores were significantly associated with severe hemorrhage (Grades III-IV), while overall antenatal corticosteroid coverage was low (26.4%). Strengthening antenatal corticosteroid administration, optimizing delivery room resuscitation, and maintaining routine bedside TFUS screening protocols are essential measures to mitigate severe intracranial injury in high-risk preterm infants.

## Data Availability

All data produced in the present work are contained in the manuscript. Anonymized raw clinical datasets are available upon reasonable request to the corresponding author, subject to institutional ethics committee regulations.

## Declarations

### Ethics Approval and Consent to Participate

Approved by the Research Ethics Committee (Comite de Etica em Pesquisa) of Fundacao Santa Casa de Misericordia do Para (CAAE: 20702919.2.0000.5171). Patient consent was waived due to the retrospective use of anonymized electronic medical records.

### Funding

This research received no specific grant from any funding agency in the public, commercial, or not-for-profit sectors.

### Competing Interests

The authors declare that they have no competing interests.

### Author Contributions

TMLP and LHML contributed to study conception, medical record and ultrasound data collection, statistical analysis, and manuscript drafting. MRLA supervised the study, contributed to study design, and critically revised the final manuscript. All authors read and approved the final version.

### Data Availability

All summary statistics and stratified analyses supporting the findings of this study are included within the manuscript and its tables. De-identified individual-level dataset records are held by the authors and are available upon reasonable request subject to institutional ethics approval.

## Notes

### Competing Interest Statement

The authors have declared no competing interest.

### Author Declarations

This study was approved by the Research Ethics Committee (Comite de Etica em Pesquisa) of Fundacao Santa Casa de Misericordia do Para (FSCMPA), Belem, Para, Brazil (CAAE: 20702919.2.0000.5171). Individual informed consent was waived by the Ethics Committee due to the retrospective analysis of anonymized secondary medical record data.

### Summary of Updates

The manuscript has been revised to incorporate complete perinatal and clinical variables from the primary dataset (n = 72) and inferential statistical analyses. Specifically: (1) Abstract, Methods, Results, and Discussion were updated to include 1-minute and 5-minute Apgar scores (n = 70), antenatal corticosteroid exposure, and exogenous surfactant administration; (2) comparative statistical analysis between mild/moderate (Papile Grades I-II, n = 60) and severe GMH (Grades III-IV, n = 12) was added, demonstrating a statistically significant association between lower 1-minute Apgar scores and severe hemorrhage (p = 0.036); (3) minor typographical discrepancies in mode of delivery distribution (50.0% vaginal; 50.0% cesarean section) and maximum birth weight (1,960 g) were corrected against the raw dataset; and (4) the Results were expanded into three structured tables (Tables 1-3).

